# Mortality from tropical diseases in Peru, 2017-2026: a nationwide study of death certificates

**DOI:** 10.64898/2026.12.08.26369940

**Authors:** Cesar Copaja-Corzo, Cesar Ramal-Asayag, Juan Carlos Celis-Salinas, Edgar A. Ramírez-García, Martín Casapía-Morales

## Abstract

**Background:** The 2023-2024 coastal El Niño coincided with the largest dengue epidemic recorded in the Americas, and since March 2026 Peru has been going through another El Niño of extraordinary magnitude. Yet it is not known how many people die from tropical diseases in the country, or how many of these deaths surveillance detects.

**Methodology/Principal findings:** We analysed 1,595,155 death certificates from 2017 to 2026 using age-standardised rates corrected for unregistered deaths. Of 2,528 deaths from eight tropical diseases, dengue caused more than half (1,360). During the 2023-2024 El Niño, 527 more dengue deaths than expected were registered (95% CI 481-563), 801 after correcting for unregistered deaths, and they rose with the number of cases, not with case fatality. In 2025, even after accounting for improved registration, dengue mortality was 2.28 times that of 2018-2019 (1.68-3.09); for leptospirosis, the apparent doubling (2.01) fell to 1.25 (0.85-1.83). Death certificates recorded twice as many leptospirosis deaths as surveillance (224 versus 109) and 32% more dengue deaths, but only one third of yellow fever deaths. In Loreto, in the rainforest, adjusted mortality was 15.56 times that of the rest of Peru for snakebite envenoming (5.98-40.53) and 11.56 times for leptospirosis (5.72-23.38), and people who died from dengue were 30 years younger (median 30 versus 60).

**Conclusions/Significance:** Dengue mortality in Peru increased beyond what improved registration explains, and no single source captures all deaths from tropical diseases. With a new El Niño under way, combining death certificates and surveillance would provide the baseline for preparing the response.

**Author summary:** Tropical diseases such as dengue, leptospirosis and snakebites mainly affect the poorest people, and El Niño, which brings rain and heat to the coast of Peru, can increase the number of cases. To find out how many people die from these diseases in Peru, and where, we reviewed all death certificates in the country between 2017 and 2026 and corrected for deaths that are never registered. We found 2,528 deaths from eight diseases, more than half of them from dengue. During the 2023-2024 El Niño, dengue deaths exceeded the expected number by more than 500, because many more people fell ill, not because the disease became more deadly. Dengue mortality kept rising even after we took into account that deaths are now better registered. In Loreto, in the rainforest, dying from leptospirosis or from a snakebite was more than ten times as common as in the rest of the country. Death certificates and disease surveillance counted different deaths, so neither is enough on its own. With a new El Niño under way, combining both sources would help prepare hospitals before the cases arrive.

## Introduction

Tropical diseases still cause thousands of deaths every year in the Americas. For dengue alone, 2,207 deaths were notified in 2025, one year after the largest epidemic recorded in the region [1]. These diseases mainly affect the poorest and most marginalised populations, who have less access to timely diagnosis and treatment [2]. By 2030, the World Health Organization (WHO) aims to reduce deaths from vector-borne neglected tropical diseases, such as dengue, by 75% relative to 2016 [2]. Achieving this requires knowing where these deaths are concentrated and how they change with the climate.

Rainfall favours the transmission of dengue and leptospirosis. Standing water multiplies the breeding sites of the mosquito that transmits dengue, and heat is associated with greater transmission of the virus [3]. Floods expose people to water contaminated by rodents and are associated with more leptospirosis cases [4]. The El Niño phenomenon intensifies rainfall and heat on the Peruvian coast [5], and a model estimated that the 2023-2024 event added 9.6 million dengue cases in 57 countries in the Americas and Asia [6]. In 2026, a coastal El Niño of extraordinary magnitude, measured by the warming of the sea off the Peruvian coast, coincides with a very strong El Niño in the central Pacific, and both are expected to remain at that magnitude until February 2027 [7]. Since 1950, the sea off Peru had warmed this much only in 1982-1983 and 1997-1998 [5].

However, this evidence mostly measures cases rather than deaths [3,4,6]. In Peru, the combined mortality from these diseases has not been described. In Brazil and Argentina, death certificates have already made it possible to describe it at the national level [8,9]. The only national analysis in the country was limited to dengue and used crude rates [10]. Because registration coverage rose from 58% to 72% between 2016 and 2019 [11], such rates can mistake better registration for more disease. We therefore aimed to describe mortality from eight tropical diseases in Peru between 2017 and 2026, corrected for registration completeness, to compare it with epidemiological surveillance and to estimate excess dengue deaths during the four coastal El Niño events.

## Methods

### Study design and data source

We conducted a population-based observational study using the death certificates of the National Death Information System (SINADEF), which the Ministry of Health (MINSA) of Peru publishes as open data [12]. The database, downloaded on 30 October 2026, contained 1,595,279 certificates of deaths that occurred between 1 January 2017 and 29 October 2026, after removal of 441 exact duplicates. We excluded 124 possible duplicates (S1 Appendix, section 1) and analysed 1,595,155 certificates (Fig 1). We report the study according to the RECORD guideline [13].

**Fig 1.**
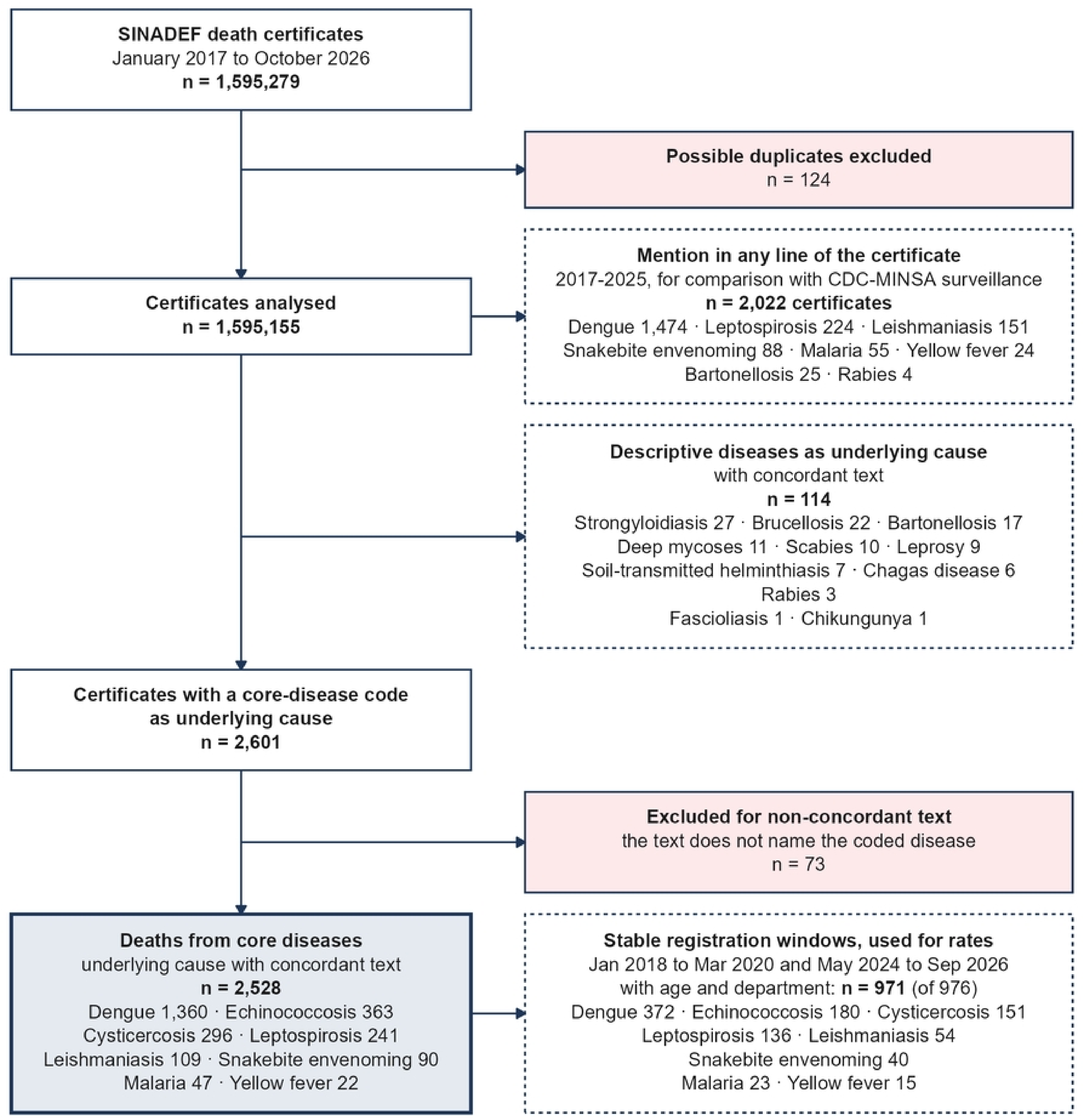
Selection of the included death certificates, Peru, January 2017 to October 2026. Core diseases: the eight diseases of the main analysis. SINADEF: National Death Information System; CDC-MINSA: National Center for Epidemiology, Prevention and Disease Control of the Ministry of Health.

### Underlying cause and case definition

We assigned the underlying cause with Iris 5.8.4, the automated coding system used by MINSA [14], from the codes of the International Classification of Diseases, 10th revision (ICD-10). We coded the certificates that contained only text (17.9%) with a dictionary of texts already coded by physicians (S1 Appendix, section 1).

We defined a case as a death with an ICD-10 code for the disease as the underlying cause and a term naming the disease in any line of the certificate (concordant text). The main analysis included eight diseases: dengue, echinococcosis, cysticercosis, leptospirosis, leishmaniasis, snakebite envenoming, malaria and yellow fever. All of them, except leptospirosis, malaria and yellow fever, are listed in the WHO road map for neglected tropical diseases [2]. We described separately 12 other diseases with few deaths (codes and terms in S1 Appendix, Table S1) and excluded four whose codes were used for other conditions (S1 Appendix, section 2). For the comparison with surveillance, we also counted deaths with the code in any line and concordant text, and searched for deaths compatible with yellow fever that the certificate did not name (S1 Appendix, section 3).

### Variables

From the certificate we took sex, age, recorded ethnicity, educational level in people aged 18 years or older, health insurance, whether the certificate was handwritten, and the place and province of death. We assigned each death to its department of residence, which also defines Loreto in the comparison with the rest of Peru, and to a natural region according to the altitude of the capital of the district of residence: highlands at 2,000 m above sea level or higher and, below that, coast on the Pacific slope and rainforest on the eastern slope (S1 Appendix, section 4).

### Analysis periods

We classified each death by registration period, because SINADEF coverage changed over time: it was low in 2017; the COVID-19 pandemic spanned April 2020 to March 2022, followed by a transition until September 2022, and from October 2022 to April 2024 there was a registration gap, until the digital signature of the certificate was introduced [15], with about 15% fewer certificates than expected (S1 Appendix, section 6). We call January 2018-March 2020 (27 months) and May 2024-September 2026 (29 months) the stable registration windows. We took the periods of coastal El Niño and their magnitude, January to April 2017 (moderate), November 2018 to January 2019 (weak) and March 2023 to February 2024 (strong), from the official chronology of the Multisectoral Commission for the National Study of the El Niño Phenomenon [5], and that of 2026, ongoing since March, from its official statements [7].

### External data sources

We took the population at 30 June by department, year, sex and five-year age group from the estimates of the National Institute of Statistics and Informatics (INEI) [16]. We estimated death registration completeness by department in 2018, 2019 and 2025 with the Adair and Lopez method [17], calibrated with the deaths from World Population Prospects 2024 [18] (S1 Appendix, Table S2). For years of life lost (YLL) we used the modified West level 26 standard life table, with a life expectancy at birth of 82.5 years in women and 80 in men [19], which is the table used by the MINSA national burden of disease study [20]. We took the deaths notified to the surveillance of the National Center for Epidemiology, Prevention and Disease Control of the Ministry of Health (CDC-MINSA) from 2017 to 2026 from the situation room reports and the year-end epidemiological bulletins [21,22].

### Statistical analysis

We used R version 4.5.2. We described the characteristics of the deaths with frequencies and percentages, and age with the median and interquartile range (IQR), without imputing missing data. We calculated rates per 1,000,000 person-years in the stable registration windows, for the country and for the 25 departments of residence, age-standardised by the direct method with the WHO World Standard Population 2000-2025 [23], with Fay-Feuer gamma 95% confidence intervals (95% CI) [24]; to correct them for registration completeness, each death was weighted by the inverse of the completeness of its department and year. We compared the 2025 rate with that of 2018-2019 using the rate ratio with 95% CI on the log scale, with and without correction for completeness. The YLL of each death were the residual life expectancy at its age, without discounting or age weighting (sensitivity analysis in S1 Appendix).

We estimated excess dengue deaths during each coastal El Niño as the difference between observed and expected deaths, from the onset of the event until four months after its end. Expected deaths came from a negative binomial regression of monthly deaths fitted only to the months without El Niño, with trend, season, population and registration completeness, which we interpolated between 2019 and 2025 for 2020-2024 and adjusted in the registration gap. We expressed the excess in registered and corrected deaths, with 95% CI by simulation (sensitivity analysis in S1 Appendix, section 6). We also compared the proportion of dengue deaths and of leptospirosis deaths among coastal residents within and outside these windows, using the prevalence ratio (PR) with log-normal 95% CI.

We compared Loreto with the rest of Peru using the ratio of their standardised and corrected rates, of deaths and of YLL, with log-normal 95% CI, and adjusted it for sex, age and registration window with a negative binomial regression for each disease. We estimated the PRs of dying outside a health facility with Poisson regression, adjusted for certificate characteristics chosen in advance and with cluster-robust standard errors by department, and repeated them with acute diseases only (S1 Appendix, section 5).

We compared SINADEF deaths from 2017 to 2025 with surveillance deaths, nationally and in Loreto, using the SINADEF/CDC-MINSA ratio with exact 95% CI, for the whole period and, for dengue, by registration period; in the sensitivity analysis we used the underlying cause only.

We approximated dengue case fatality, within and outside El Niño and by department, as its SINADEF deaths per 1,000 cases notified to CDC-MINSA (S1 Appendix, section 7).

### Ethics statement

We used open-access, free-to-use data, anonymised and without names or identity document numbers, and we reported only aggregate figures; therefore, the study did not require review by an ethics committee. Informed consent was not required, and the study poses no risk to the privacy of individuals.

## Results

### Included deaths and their characteristics

A total of 2,528 deaths were included (Fig 1): 1,360 from dengue (53.8%), 363 from echinococcosis (14.4%), 296 from cysticercosis (11.7%) and 241 from leptospirosis (9.5%). Of the deceased, 54.7% were men, and the median age was 57 years (IQR 34-74); for malaria it was 26 years, and 19 of its 47 deaths (40.4%) were in people younger than 15 years (S1 Appendix, Table S3). Of those who died from dengue, 61.2% lived on the coast; of those who died from echinococcosis, 76.0% lived in the highlands; and of those who died from malaria, 89.4% lived in the rainforest. Of all deaths, 30.5% occurred during the registration gap, as did 44.9% of dengue deaths.

### Rates, geographical distribution and years of life lost

In the stable registration windows, 971 deaths were analysed, including 372 of the 1,360 dengue deaths (27.4%). Dengue had the highest standardised and corrected rate, 2.90 per million person-years (95% CI 2.65-3.18; Table 1). Correction for completeness increased the rates by 24% to 68%, depending on the disease (S1 Appendix, Table S4). By department, the highest dengue rate was in Madre de Dios, 78.87 per million person-years. Piura had more dengue deaths than any other department (284) but ranked 7th by rate (Fig 2; S1 Appendix, Table S2). Leptospirosis was the 4th cause by number of deaths and the 2nd by YLL. The sensitivity analyses did not change the top five positions (S1 Appendix, Table S4).

**Fig 2.**
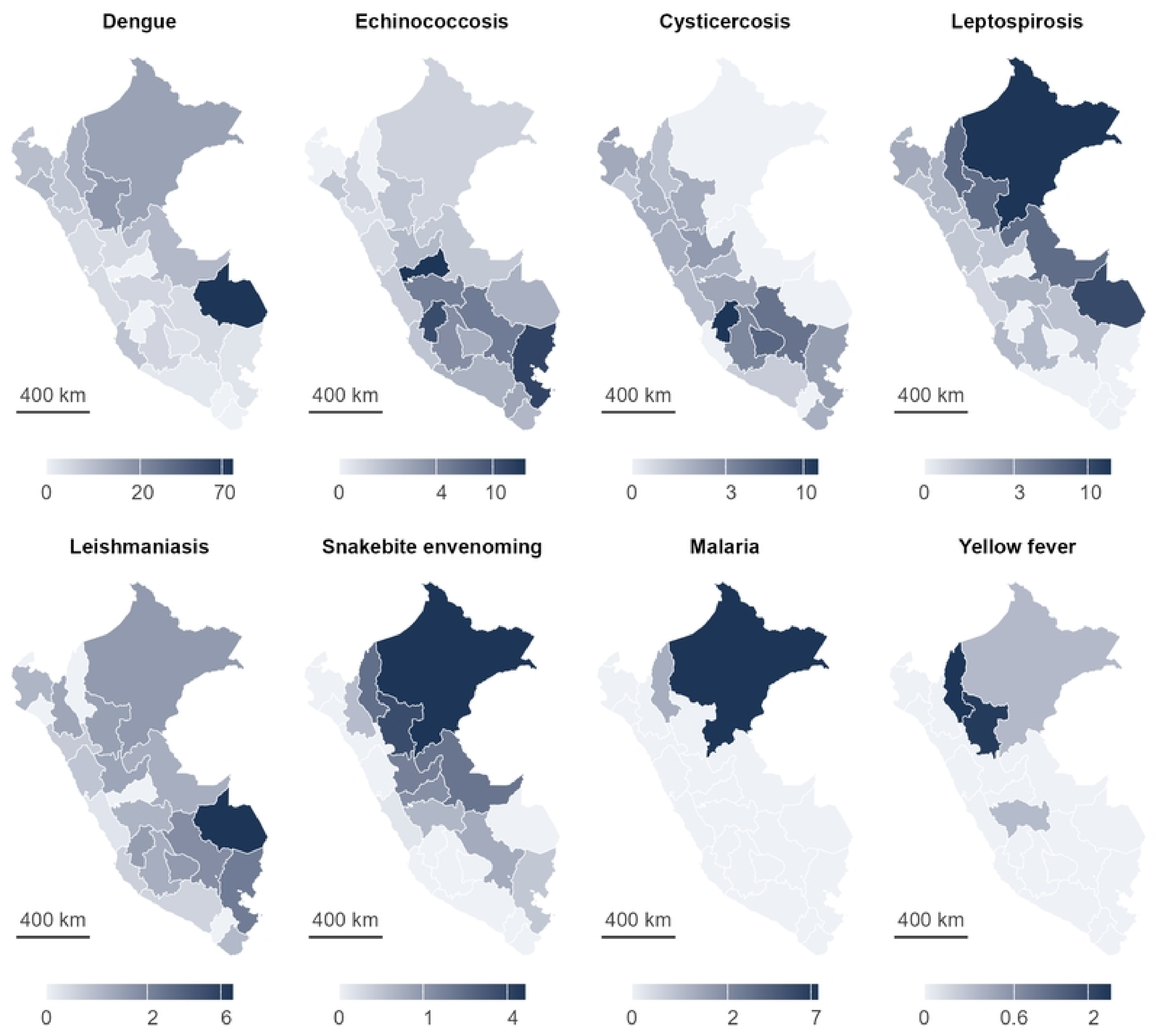
Age-standardised and completeness-corrected mortality rate by department of residence, Peru, January 2018-March 2020 and May 2024-September 2026. Rates per million person-years. Each map has its own square-root colour scale.

**Table 1.** Deaths, mortality rates, change over time and years of life lost from eight tropical diseases, Peru and Loreto, 2017-2026.

| **Disease** | **Deaths, 2017-2026** | **Peru rate per million person-years<sup>a</sup> (95% CI)** | **Rate ratio 2025/2018-2019<sup>b</sup> (95% CI)** | **Loreto rate per million person-years<sup>a</sup> (95% CI)** | **Adjusted Loreto/rest of Peru ratio<sup>c</sup> (95% CI)** | **Peru YLL (YLL per death)** | **Loreto YLL (% of Peru)** |
|---|---|---|---|---|---|---|---|
| Dengue | 1,360 | 2.90 (2.65-3.18) | 2.28 (1.68-3.09) | 12.04 (9.03-15.84) | 2.96 (1.09-8.02) | 42,297 (31.2) | 3,938 (9) |
| Echinococcosis | 363 | 1.46 (1.29-1.66) | 0.61 (0.44-0.85) | 0.33 (0.01-1.71) | NA | 9,303 (25.6) | 13 (<1) |
| Cysticercosis | 296 | 1.22 (1.06-1.40) | 0.40 (0.26-0.60) | 0.00 (0.00-1.10) | NA | 7,678 (26.1) | 31 (<1) |
| Leptospirosis | 241 | 1.22 (1.05-1.40) | 1.25 (0.85-1.83) | 13.01 (9.80-17.02) | 11.56 (5.72-23.38) | 10,149 (42.5) | 3,392 (33) |
| Leishmaniasis | 109 | 0.41 (0.32-0.52) | 0.64 (0.35-1.17) | 1.27 (0.37-3.16) | NA | 2,231 (20.5) | 190 (9) |
| Snakebite envenoming | 90 | 0.37 (0.28-0.48) | 0.69 (0.35-1.37) | 4.90 (2.95-7.71) | 15.56 (5.98-40.53) | 3,382 (38.0) | 1,170 (35) |
| Malaria | 47 | 0.24 (0.17-0.33) | 0.70 (0.29-1.69) | 7.56 (5.22-10.68) | NA | 2,270 (48.3) | 1,778 (78) |
| Yellow fever | 22 | 0.12 (0.07-0.19) | 9.66 (2.09-44.66) | 0.19 (0.01-1.37) | NA | 1,000 (45.5) | 67 (7) |
| **Total** | 2,528 |  |  |  |  | 78,310 (31.1) | 10,579 (14) |

95% CI: 95% confidence interval; YLL: years of life lost; NA: not applicable (fewer than 3 deaths in Loreto or in the rest of Peru). <sup>a</sup> Age-standardised and corrected for registration completeness, in the stable registration windows (January 2018-March 2020 and May 2024-September 2026). <sup>b</sup> Ratio of the standardised and corrected rates. <sup>c</sup> Negative binomial regression adjusted for sex, age and registration window. Source: prepared by the authors with data from SINADEF and the INEI population estimates.

### Change over time

Dengue deaths peaked three months after the onset of coastal El Niño in 2023, with 116 in June, and four months after its onset in 2017 (Fig 3). Between March 2023 and June 2024 there were 665 dengue deaths against 138 expected, an excess of 527 registered deaths (95% CI 481-563) and of 801 after correction for completeness (95% CI 731-856). In 2017 and between March and September 2026, the excess was smaller, 38 and 51 registered deaths, respectively, and, unlike that of 2023-2024, did not persist when a linear trend was used; in the weak event of 2018-2019 there was no excess (S1 Appendix, Table S5). During El Niño, 86.5% of dengue deaths were among coastal residents, compared with 25.6% outside it (PR 3.38; 95% CI 2.92-3.92). For leptospirosis, the proportion was 27.4% versus 16.5% (PR 1.66; 95% CI 1.00-2.78); on the coast there were 6 deaths or fewer per year until 2024, 13 in 2025 and 15 between January and September 2026, as many as in the rainforest. In 2025, the standardised and corrected rate was 2.28 times that of 2018-2019 for dengue (95% CI 1.68-3.09) and 1.25 times for leptospirosis (95% CI 0.85-1.83); without correction, the ratios were 3.33 and 2.01 (S1 Appendix, Table S4). The ratio was 0.61 for echinococcosis and 0.40 for cysticercosis, and yellow fever went from 1 death in 2018-2019 to 8 in 2025 (Table 1).

**Fig 3.**
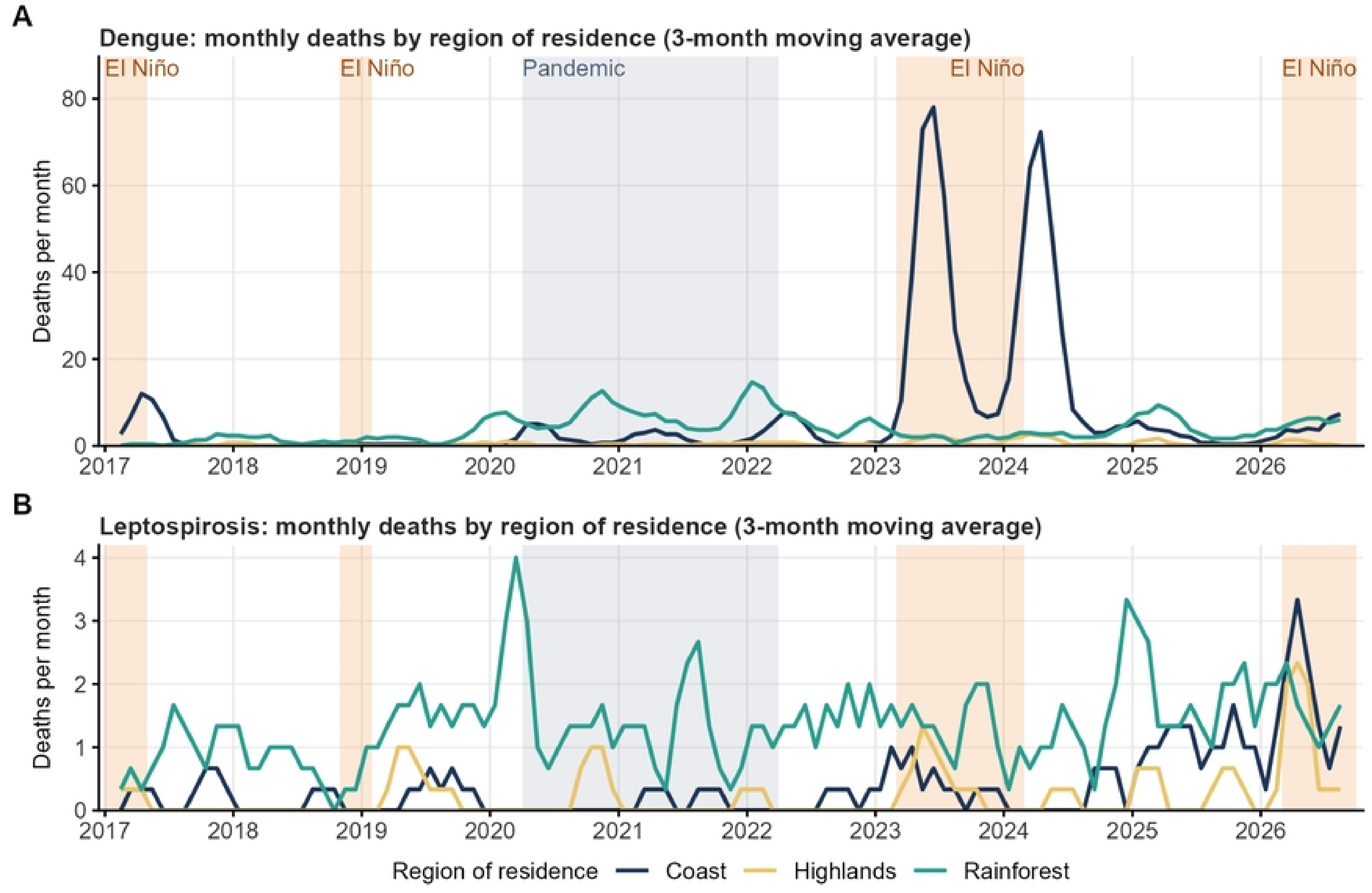
Monthly deaths from dengue (A) and leptospirosis (B) by region of residence, Peru, January 2017 to September 2026. Coastal El Niño (orange bands): January-April 2017, November 2018-January 2019, March 2023-February 2024 and since March 2026. COVID-19 pandemic (grey band): April 2020-March 2022. Between October 2022 and April 2024 (registration gap), about 15% fewer certificates than expected were registered. Region of residence: natural region of the district (Coast, Highlands or Rainforest). Curves: centred 3-month moving average; the value for each month is the average of that month with the previous and the following month.

### Loreto versus the rest of Peru

Loreto, with 3.1% of the population, accounted for 235 of the 2,528 deaths (9.3%) and 10,579 of the YLL (13.5%), including 78% of the YLL from malaria and one third of those from leptospirosis and snakebite envenoming (Table 1). Those who died in Loreto were younger: median age of 30 years for dengue, compared with 60 in the rest of Peru. In the windows, Loreto had the highest rate of the 25 departments for leptospirosis, snakebite envenoming and malaria, and 22 of the 23 malaria deaths were among its residents (S1 Appendix, Table S2). Adjusted for sex, age and window, its mortality was 15.56 times that of the rest of Peru for snakebite envenoming (95% CI 5.98-40.53), 11.56 times for leptospirosis (95% CI 5.72-23.38) and 2.96 times for dengue (95% CI 1.09-8.02; S1 Appendix, Table S6).

### Deaths outside a health facility

Of 2,486 deaths with complete data, 613 (24.7%) occurred outside a health facility, ranging from 4% for leptospirosis to 61% for leishmaniasis (S1 Appendix, Table S7). Compared with dengue, the adjusted prevalence was higher for leishmaniasis (PR 2.63; 95% CI 2.08-3.32), cysticercosis (1.97; 1.67-2.34), snakebite envenoming (1.52; 1.13-2.05) and echinococcosis (1.42; 1.16-1.73). It was also higher among decedents of Andean Indigenous ethnicity (PR 1.30; 95% CI 1.14-1.49), residents of the highlands (1.26; 1.02-1.56) and people aged 60 years or older (1.21; 1.04-1.40), and lower among people insured by EsSalud compared with SIS (0.64; 0.52-0.79). With acute diseases only, the PRs for snakebite envenoming, leptospirosis and EsSalud were similar (S1 Appendix, Table S7).

### Death certificates versus surveillance

Between 2017 and 2025, SINADEF recorded 1,474 dengue deaths and CDC-MINSA epidemiological surveillance notified 1,120 (ratio 1.32; 95% CI 1.22-1.42). SINADEF also recorded more deaths than surveillance from leptospirosis (224 versus 109; ratio 2.06; 95% CI 1.63-2.61) and leishmaniasis (151 versus 2), and fewer from yellow fever (24 versus 71; ratio 0.34; 95% CI 0.20-0.54); for malaria and snakebite envenoming the figures were similar (S1 Appendix, Table S8). For dengue, the ratio changed with the period: 2.01 in 2020-2022 (95% CI 1.71-2.38), 0.98 in the 2023 epidemic and 1.55 in 2024-2025.

In Loreto, SINADEF recorded 79 leptospirosis deaths and surveillance notified 35 (ratio 2.26; 95% CI 1.50-3.46). When only deaths with the disease as the underlying cause were counted, the national ratio fell to 1.10 for dengue and to 1.81 for leptospirosis.

## Discussion

To our knowledge, this is the first analysis of mortality from multiple tropical diseases in Peru that uses the underlying cause of death, age standardisation and correction for registration completeness. Dengue was the leading cause of death and of YLL, and half of its deaths occurred during the 2023 and 2024 epidemics. During the 2023-2024 coastal El Niño, there was an excess of 527 registered dengue deaths. One in four deaths from tropical diseases occurred outside a health facility, compared with almost half of all deaths in Peru between 2017 and April 2024 [25].

Tropical disease mortality in Peru followed a different pattern from that of countries with national series. In Brazil, where Chagas disease caused three in four of these deaths, and in Argentina, mortality declined [8,9]. In Peru, echinococcosis and cysticercosis declined, but dengue increased. The only previous national study associated dengue mortality with rainfall and temperature anomalies, without correcting for registration completeness [10]. With this correction, the increase in dengue mortality persisted, whereas that in leptospirosis was largely explained by the improvement in registration, which in Loreto went from capturing one third of deaths to capturing more than four in five. Without this correction, better registration can be mistaken for more deaths.

Leptospirosis mainly affected men of working age, as in global estimates [26]: 61% of those who died were men and half were aged 39 years or younger. Between 2017 and 2025, SINADEF recorded 224 leptospirosis deaths, twice the 109 notified by surveillance. The certificate records the diagnosis of the physician, who may confuse dengue with leptospirosis, in either direction, when both circulate at the same time; surveillance, by contrast, counts only notified cases that meet its case definition and separates confirmed deaths from those still under investigation [21]. Case definitions leave out true cases: in Sri Lanka, the surveillance case definition failed to identify half of laboratory-confirmed leptospirosis cases [27]. The opposite occurred for yellow fever, perhaps because the certificate recorded the complication rather than the disease, as in Puerto Rico, where the certificate mentioned dengue in only 5 of 11 confirmed dengue deaths [28]. Surveillance better confirms the cause and the certificate records deaths that were never notified, so only together do they approach the true burden.

During El Niño, dengue cases multiplied, but approximate case fatality did not increase (S1 Appendix, Fig S1 and Table S10). It did vary between departments: in 2023 and 2024 it was 1.10 per 1,000 notified cases in Loreto and 2.99 in Lambayeque (S1 Appendix, Table S10), a difference already described in the 2023 epidemic [29]. These results and the lessons of that epidemic suggest five measures to reduce dengue and leptospirosis deaths ahead of the 2026-2027 El Niño. First, each hospital and health network should agree with its authorities on a plan with a budget, beds and trained staff before cases peak: in 2017 and 2023, dengue deaths peaked three to four months after the onset of El Niño (Fig 3). Second, patients with warning signs should be managed in clinical monitoring units and should not be discharged from the emergency department; in Puerto Rico, deaths were associated with failure to recognise these signs and with prolonged stays in the emergency department [28]. Third, the primary care level, with trained general practitioners, should manage cases without warning signs and refer the others in time [29]. Fourth, campaigns should encourage people to seek care when warning signs appear, because 18% of dengue deaths occurred outside a health facility (S1 Appendix, Table S7). Fifth, when leptospirosis is suspected, for example fever after a flood, antibiotics should be started without waiting for the test, which takes about a week to become positive [30].

This study has limitations. First, the underlying cause was reconstructed with Iris and we required the certificate to name the disease, which may have excluded deaths in which the physician recorded only the complication, such as liver failure or shock. Second, the completeness correction was the same for all causes and within each department; if registration is less complete in rural rainforest areas, the corrected rates underestimate the burden. Third, the rates do not include the 2023 and 2024 dengue epidemics, which we measured as excess deaths; this excess is a temporal association, which coincided with the largest dengue epidemic in the Americas [1], and the model does not separate it from other factors, such as circulating serotypes. We also did not redistribute garbage codes, such as unspecified sepsis. Fourth, the comparison with surveillance was aggregate, between sources that share deaths, and measures discrepancy, not under-registration. Fifth, the prevalence ratios for place of death are associations, not causal effects. Almost all of these limitations lead to underestimation of the true burden.

In 2025, dengue mortality in Peru exceeded its level before the 2023 and 2024 epidemics even after correcting for the improvement in registration, which, by contrast, explained much of the increase in leptospirosis. During El Niño, dengue deaths rose with the number of cases and not with case fatality. In Loreto, mortality from leptospirosis, snakebite envenoming and malaria was higher than in the rest of Peru, with deaths at younger ages. Because death certificates and surveillance capture different deaths, combining both sources would allow better estimation of the burden and guide preparedness for the 2026-2027 El Niño.

## Data Availability

All data needed to replicate the findings are within the manuscript and its Supporting Information files: the dataset of the analysed deaths is provided as S1 Data and the R analysis code as S1 File. The source death certificates are openly available from the Peruvian Ministry of Health (SINADEF, https://files.minsa.gob.pe/s/RjeWiJt2wX3pMdG), and the surveillance deaths from the CDC-MINSA situation room (https://www.dge.gob.pe/portalnuevo/sala-de-situacion/) and epidemiological bulletins.

https://files.minsa.gob.pe/s/RjeWiJt2wX3pMdG

## Acknowledgments

A large language model (Claude, Anthropic) was used to assist with reviewing the translation, correcting syntax errors, reviewing the R analysis code and detecting possible inconsistencies in the text and in the data. The conception of the study, data analysis, interpretation of the results and writing were the sole responsibility of the authors, who reviewed and approved the final version.

## Supporting information

**S1 Appendix. Supplementary methods, tables and figure.** Data cleaning and coding of the underlying cause, excluded diseases, deaths compatible with yellow fever, natural region, model of the place of death, excess dengue deaths during coastal El Niño and approximate dengue case fatality (sections 1-7); Tables S1-S10 and Fig S1.

**S1 Checklist. RECORD checklist (with STROBE items).**

**S1 Data. Dataset of the analysed deaths.** One row per death certificate of the eight core diseases, with the variables used in the analysis.

**S1 File. R code of the analysis.**

**S1 Text. Abstract in Spanish (Resumen).**

